# Use of Evidence-Based Learning Strategies in General and Large Language Model-Assisted Study Among Medical Students: A Cross-Sectional Survey Study

**DOI:** 10.64898/2026.12.20.26371056

**Authors:** Ben Jakob Lücking, Michail Mordvintsev, Constantin Möller, Sebastian Jänichen, Johanna von Pölnitz, Ornella de Vries, Yasmin Rasuli, Leonid Rasuli, Temor Rafiq, Henry Risch, Parisa Moll-Khosrawi

## Abstract

**Background:** Large language models (LLMs) can support effective learning strategies such as retrieval practice or spaced repetition, but can also provide summaries, explanations and solutions, inviting passive strategies that feel easier but reduce active learner effort. How students integrate established evidence-based learning strategies into LLM-assisted studying remains unclear.

**Objective:** We examined whether medical students report different learning strategies in LLM-assisted versus general study and whether metacognitive beliefs about effective learning are associated with strategy use in both contexts.

**Methods:** We conducted a cross-sectional web-based survey of medical students at the University Medical Center Hamburg-Eppendorf, Germany, recruited in person during curricular teaching sessions. Of 813 questionnaires accessed, 539 were submitted and 447 formed the analytic sample. The questions addressed learning strategies in general and LLM-assisted study, alongside LLM use, metacognitive beliefs and self-reported examination performance. Paired and nonparametric analyses were used.

**Results:** Among 447 students, 338 (75.6%) reported using LLMs for studying. Among LLM users, evidence-based strategies (self-testing with practice questions, flashcards, distributed practice, interleaving and generation before study) were reported less often in LLM-assisted than in general study, at the primary threshold of at least monthly use, with differences ranging from 12 to 38 percentage points (all *P*<.001 except practice questions, *P*=.006), whereas among the passive strategies rereading was more common with LLMs (+28 percentage points; *P*<.001). Metacognitive beliefs were associated with evidence-based strategy use in general study but not detectably with LLM-assisted strategy use (belief-by-context interaction for the free-recall belief: pooled odds ratio 0.50, 95% CI 0.29-0.85, *P*=.01).

**Conclusions:** Medical students appear not to consistently transfer evidence-based learning strategies into LLM-assisted study, even when they endorse and use these strategies in general studying. These context-dependent patterns motivate evaluating LLM-specific support for applying evidence-based learning strategies.

## Introduction

### Background

Effective learning in medical school depends on which learning strategies students use, because evidence highlights that retrieval practice, spaced repetition, interleaving and pretesting outperform passive alternatives such as rereading, highlighting and cramming [1–3]. What unites these evidence-based strategies is that they make learning feel slower and more effortful, while producing stronger long-term retention [4]. Conditions of this kind are termed desirable difficulties, because they impair the subjectively perceived learning performance but actually improve retention and deep learning [4]. Perceived effort also shapes how learners judge their own learning. The more effortful studying feels, the lower students rate how much they have learned from it [5]. Therefore, although students can mostly recognize which strategies are effective when asked to compare them, knowledge of specific techniques such as retrieval practice and interleaving remains limited [6, 7], and students still avoid them, citing time and cognitive cost [8].

Large language models (LLMs) have become part of everyday studying and their low-friction explanations, summaries and solutions raise the concern that they remove precisely the effort (desirable difficulties) that makes learning durable [4]. Artificial intelligence (AI) has developed faster than medical curricula have adapted, and students’ use of these tools has remained largely unguided [9–11]. While most students in medical, dental and veterinary programs surveyed internationally report that their curriculum offers no teaching on AI, the great majority of German and surveyed US medical students report using AI tools for their studies [9–11]. The evidence on the effectiveness of AI for learning remains inconclusive; generative AI improves learning outcomes on average, but this benefit depends substantially on how the tool is integrated into the learning process [12–14]. In one meta-analysis, the observed effect was large when students received teacher support during their interactions with generative AI but was not significant when such support was absent [13].

Although the use of AI for learning and studying is unlikely to be reversed, the transition into curricula and students’ efforts should be based on and integrate established theories of learning psychology. One of these theories is cognitive load theory [15], which describes that working memory has limited capacity. Cognitive load comprises ***intrinsic load*** arising from task complexity, ***extraneous load*** caused by the way information is presented, and ***germane load*** reflecting cognitive resources devoted to learning and schema construction [15]. The unguided use of AI for learning may put this at risk in two ways:

First, LLM assistance lowers the mental effort students invest. Compared with students using a conventional search engine, students working with an LLM reported lower intrinsic, extraneous and germane cognitive load and the reduction in germane load, the effort that goes into building understanding, accounted for the lower quality of the justifications they produced [16]. Second, what students gain while assisted does not necessarily remain once the assistance is gone. In a field experiment in high school mathematics, students who had practiced with a standard GPT-4 interface subsequently performed worse on an unassisted exam than peers who never had access [17], and a small randomized trial in medical students found no significant retention advantage of ChatGPT-assisted quizzing over other online resources one week later [18]. These findings indicate that durable learning depends on the mental work the learner performs and an assistant that takes this work over lowers exactly the germane load that learning requires, a tendency described as cognitive offloading and in AI-assisted learning as metacognitive laziness [19, 20]. Therefore, whether LLM-assisted study bypasses or preserves desirable difficulties depends entirely on how the tool is used. The same system can provide an explanation for rereading (ineffective learning strategy) or prompt learners to retrieve and explain the material before receiving feedback and help structure spaced review (effective learning strategies) [21, 22]. Surveys have primarily examined LLM uptake, purposes and perceptions rather than the learning strategies underlying their use and application [23–25].

Regarding published evidence, two further questions arise: First, does reported learning strategy use differ between LLM-assisted and general study within the same students? So far, reported AI-assisted strategy use is associated with AI-use intensity [26], but between-student associations may also reflect differences in general study habits. Chat-log analyses reveal patterns such as spacing and interleaving [27], yet cannot establish cross-context differences without information on general studying. Within-student assessment therefore places LLM-assisted strategy use in the context of each student’s broader study habits. Second, are metacognitive beliefs about effective learning associated with strategy use in both contexts, general studying and AI-assisted studying? Those beliefs are only partly reflected in conventional study behavior [28–31], and whether they are reflected at all in AI-assisted study remains unknown. This distinction is important because a knowledge gap can be addressed through general instruction, whereas a situational gap may require medium-specific training [32, 33]. The extent of LLM use should be distinguished from the strategies employed, particularly evidence-based versus passive approaches. A secondary exploratory question is whether examination performance is associated with LLM use and the strategies employed.

## Objectives

To our knowledge, no empirical study has yet characterized medical students’ self-directed LLM-assisted learning strategies using desirable difficulties as a framework. Therefore, we conducted a cross-sectional survey of medical students at a German medical school to characterize LLM-assisted learning strategies and compare evidence-based as well as passive learning strategies in general and LLM-assisted study within the same students. We examined associations between metacognitive beliefs and strategy use in each context. Associations of self-reported examination performance with general study strategies and the amount and composition of LLM use were examined as secondary, exploratory analyses.

## Methods

### Ethical Considerations

A comprehensive study protocol was submitted to and reviewed by the Ethics Committee of the Hamburg Medical Association (Ethik-Kommission der Ärztekammer Hamburg, Hamburg, Germany; reference number: 2025-300668-WF). The committee determined that formal ethical review was not required under Section 9 of the Hamburg Law on Healthcare Professions (§ 9 Hamburgisches Kammergesetz für Heilberufe), as the project did not constitute research involving human subjects according to Article 6 of the Declaration of Helsinki. Participation was voluntary and anonymous and no incentives were offered. Students were informed about the study aims, the estimated duration, the voluntary and anonymous nature of participation and data protection, and the questionnaire was preceded by a participant information and consent page; consent was given by proceeding to the survey. No cookies were set and no IP addresses were logged, and the dataset contains no information that could identify individual participants.

### Study Design

We administered a cross-sectional, web-based, closed survey among medical students at the University Medical Center Hamburg-Eppendorf, University of Hamburg, Germany, from January 2026 to July 2026, in two waves: January 22-30, 2026, and June 3 to July 27, 2026. The study is reported in accordance with the Checklist for Reporting Results of Internet E-Surveys (CHERRIES) [34] and the Strengthening the Reporting of Observational Studies in Epidemiology (STROBE) [35] statement for cross-sectional studies (Multimedia Appendices 9 and 10).

The medical curriculum at the surveyed faculty is a horizontally and vertically integrated curriculum, building on learning spirals [36, 37]. Clinical and preclinical contents are integrated across 10 semesters, and the last year (final year) consists of full-time clinical rotations. Participants were grouped a priori into three curricular stages by semester of enrollment: preclinical (semesters 1-3), clinical (semesters 4-10) and final-year stage (semesters 11-12); semesters are abbreviated as S1 to S12 throughout. Nine of the 12 semesters contributed to the primary sample. No questionnaire was sent to semesters 3 and 5 and second-semester students were surveyed only in the separate ninth deployment (see Participants and Sample).

### Setting and Recruitment

Recruitment took place exclusively in person: At the beginning or end of curricular teaching sessions (lectures and seminars) of the respective cohorts, students were informed about the study and its estimated duration of 5 to 10 minutes and were presented with a link and QR code to the questionnaire. The survey was not advertised publicly, on institutional websites or on social media, and no contact by email took place. The questionnaire was deployed nine times across two waves, each deployment addressing one defined semester cohort through a cohort-specific link (Table S3 in Multimedia Appendix 5). The first wave (January 22-30, 2026; winter semester 2025/26) comprised two deployments and addressed the first-semester cohort. The second wave (June 3 to July 27, 2026; summer semester 2026) comprised seven deployments covering one preclinical semester, clinical semesters and the final year.

Because no register of attendees was kept, the number of students exposed to an announcement could not be determined and the view rate as defined by CHERRIES [34] is therefore not calculable. No a priori sample size calculation was performed as we aimed to recruit the largest achievable sample within the two data collection periods.

### Participants and Sample

All students enrolled in the integrated medical curriculum (iMED) were eligible and there were no further inclusion criteria. Only questionnaires that were completed and submitted on the final page were included in the analysis. The primary sample comprised 8 of the 9 deployments; the ninth re-approached the first-wave cohort after it had progressed to the second semester and was planned a priori as a separate cohort-level plausibility check.

Two exclusion rules were applied to the primary sample. First, respondents who failed an instructed-response attention check (an item instructing participants to select one specified answer; see Data Quality) were excluded. Second, respondents who indicated that they had already taken part in the survey were excluded.

### Questionnaire

The questionnaire was developed in German by the research group, based on the cognitive-science literature on evidence-based learning strategies. All items on general study behavior except four ordinal frequency items and one forced-choice item were adapted from published surveys of student study habits by Hartwig and Dunlosky [28], Kornell and Bjork [30], and Karpicke et al. [31]. The items on LLM-assisted strategies were newly constructed for this study. The full German wording, an English translation and the source of each adapted item are provided as Multimedia Appendix 4.

To assess item comprehension and content validity, the questionnaire was pretested in cognitive interviews with 5 medical students from the target population who were not involved in the study and did not take part in the survey. All items were probed with think-aloud, paraphrasing and targeted verbal probes addressing comprehension, recall and response judgment [38], and the questionnaire was revised accordingly.

The instrument was administered via LimeSurvey (version 5.6.26; LimeSurvey GmbH) hosted on servers of the University of Hamburg. It comprised 46 to 50 items, depending on the cohort-appropriate examination items and a prior-participation item that was included in five of the nine deployments (48 items in the consolidated version reproduced in Multimedia Appendix 4), distributed over 5 screens, preceded by a participant information and consent page. Item order was fixed and not randomized. Adaptive questioning was used: The modules on the extent of LLM use, acceptance and LLM-assisted learning strategies were shown only to participants who reported using LLMs for studying at least rarely. Completeness was enforced server-side, with explicit nonresponse options for gender and for the examination grade. Participants could navigate back and revise their answers before submission; no summary review screen was shown.

### Measures

#### General study behavior

Four items assessed how frequently participants used pretesting, spaced repetition, retrieval practice and interleaving in their overall studying, each on a 7-point frequency scale (0=never, 1=less than once a month, 2=1-3 times per month, 3=1-3 times per week, 4=4-6 times per week, 5=daily, 6=several times daily). A 10-option checklist recorded which study techniques participants used regularly and a set of forced-choice items contrasted opposing approaches (for example, distributing study across several sessions versus studying shortly before the examination). Two of these items also served as the metacognitive belief measures: whether participants would rather recall a chapter from memory than reread it, and whether they quiz themselves because they learn more that way than by rereading. Each had further response options, so the non-endorsing group pools all other answers.

#### LLM-assisted learning strategies

Eighteen items described concrete study behaviors performed with an LLM, rated on the same 7-point frequency scale. Items were classified a priori by the study team as evidence-based (11 items implementing retrieval practice, spacing, interleaving, or generation before study; for example, “having the LLM quiz me on a topic”) or passive (7 items centered on receiving and rereading LLM output or avoiding generative effort; for example, “having lecture content summarized and rereading the summary”). The instrument was constructed so that three pairs of LLM items differed only in whether the evidence-based or the passive variant of an otherwise identical action was used (for example, requesting an explanation and then self-testing on it versus requesting an explanation without self-testing), enabling within-person contrasts. Multimedia Appendix 6 lists, for every strategy, the general-behavior item, the corresponding LLM item or items, the response format of each and the difference in meaning that remains after matching. Throughout, general study and LLM-assisted study are referred to as the two channels. The composition of LLM-assisted strategy use was expressed as the share of evidence-based strategies in total LLM strategy use: the summed frequency scores of the 11 evidence-based items divided by those of all 18 (undefined for the 3 users who reported none).

#### Extent of LLM use

Three items recorded the frequency of LLM use for studying (same 7-point scale), the hours per typical study week spent studying with LLMs (7 ordered categories) and the estimated percentage of total self-study time involving LLMs (open numeric entry, 0-100). Users were grouped by the share of self-study time spent with LLMs: non-users (0%), moderate users (<50% of self-study time) and heavy users (≥50%). *Perceptions.* Participants rated how effortful studying felt with and without LLMs (5-point scale from very difficult/strenuous to very easy), their agreement that LLMs increase learning efficiency and are easy to use, their intention to continue using them (5-point Likert) and the perceived change in weekly study time attributable to LLMs (5-point scale from much longer to much shorter).

#### Examination performance (secondary, exploratory)

Participants reported their grade in the most recent end of term examination of the iMED curriculum on a German scale (1=very good to 4=pass, plus fail), and final-year students reported the grade of the Second State Examination. Students who had completed more than one end-of-semester examination could report a grade for each; where more than one grade was reported, all entered the module-wise standardization and were averaged at the participant level. *Sociodemographic variables* comprised age (5 ordered categories), gender and semester of enrollment.

### Data Quality

An instructed-response attention check (“please select the option ‘rarely’”) was embedded in the matrix of LLM strategy items. Because that matrix was displayed only to participants reporting at least some LLM use, non-users never received the check and could not fail it. Completion time, computed as the interval between the recorded start and submission timestamps, had a median of 8.8 minutes (IQR 6.8-11.3) in the analytic sample. The shortest submission took 2.7 minutes, so no time-based exclusion criterion was applied. Missing data were handled by available-case analysis, and the denominator is reported for every analysis.

### Statistical Analysis

All analyses were performed in R (version 4.5.1; R Foundation for Statistical Computing). Ordinal frequency items were treated as scores from 0 to 6. For the three measures of the extent of LLM use, non-users were assigned a value of zero. All analyses of LLM-assisted strategies were restricted to LLM users, who form the denominator throughout. Given the ordinal scaling and skewed distributions, most inferential tests were nonparametric; two-sided tests with α=.05 were used throughout and exact *P* values alongside effect sizes are reported where practical. Binomial tests were used for the general-study forced choices, Wilcoxon signed-rank tests for perceived ease, Cramér V as the effect size for 2×2 associations, and ε²=H/(n−1) as the effect size for Kruskal-Wallis tests. Corrections for multiple testing are stated with each analysis. The Holm procedure was applied within each family of pairwise or paired comparisons: the comparisons between curricular stages, the forced-choice and within-LLM contrasts, the nine channel contrasts and the pairwise comparisons of grade groups. The Benjamini-Hochberg procedure was applied within each family of tests in Multimedia Appendices 2 and 3 and to the comparisons with the separately analyzed follow-up deployment. All other analyses, the belief-behavior analyses, the sensitivity analyses in Multimedia Appendices 7 and 8 and the remaining grade analyses, are exploratory and reported without correction. Throughout, q denotes a Benjamini-Hochberg adjusted *P* value.

#### Dichotomization

Where the frequency items had to be compared with the binary items of the general-behavior module, the LLM-side scores were dichotomized. Two thresholds were used and are stated with every analysis: at least monthly use (score ≥2) for the channel comparison and at least weekly use (score ≥3) for the belief-behavior analysis, where the general-side anchors describe habitual rather than occasional behavior. All dichotomization choices were varied systematically in the sensitivity analyses (Multimedia Appendices 7 and 8).

#### Comparison of the same strategy with LLMs and in general learning

Because both channels were reported by the same participants, the paired proportions were compared with the McNemar test with continuity correction and *P* values were adjusted with the Holm procedure across the nine contrasts of that analysis. Where the general and the LLM side were measured on the same 7-point frequency scale, the two sides were dichotomized at the same threshold; where the general side was recorded as a binary checklist item, that item was used unchanged. Both specifications are reported, with the wording-coherent anchor as the primary one.

#### Contrasts between opposing strategies within LLM use

Pairs of LLM items differing only in whether the evidence-based or the passive variant of an otherwise identical action was used were compared with Wilcoxon signed-rank tests, with the effect size *r* = |z|/√n. Participants reporting neither variant of a pair were excluded from that contrast, so that each contrast was conditioned on some use of the pair; denominators therefore differed between contrasts and are reported for each.

#### Group comparisons

Differences between non-users, moderate users and heavy users in general study behavior were tested with logistic regression (likelihood-ratio test) for the binary items and a rank ANOVA for the frequency items. Comparisons between the three curricular stages and of grades between the three user groups used Kruskal-Wallis tests followed by pairwise Mann-Whitney tests. Where an analysis had to be adjusted for continuous covariates, outcome and covariates were rank-transformed and the analysis was carried out on the residual ranks; the resulting partial rank correlation is reported as ρadj, with the share of self-study time with LLMs, weekly hours, use frequency, curricular stage and the general strategy index as covariates.

#### Categorical associations

Two-by-two associations were tested with the χ² test with continuity correction. Differences between two independent proportions are reported with Wald 95% confidence intervals, and differences between paired proportions with Wald 95% confidence intervals based on the discordant cells.

#### Belief-by-context interaction

To test whether the association between a metacognitive belief and strategy use differed between general and LLM-assisted study, each matched contrast was modeled with generalized estimating equations (binomial family, logit link, exchangeable working correlation, student as cluster) including belief, context and their interaction. Models were fitted using geeglm (R package geepack) with robust standard errors and general study as the reference context. Interaction odds ratios (ORs) are reported with Wald intervals, per contrast and, for the two free-recall contrasts, pooled with row fixed effects; they indicate weaker belief-behavior associations during LLM-assisted study when below 1 for evidence-based strategies or above 1 for passive strategies. Context differences in prevalence differences are the observed differences-in-differences, reported with percentile bootstrap intervals resampling students (4000 resamples; 2000 for the pooled estimates). Like the other analyses of metacognitive beliefs, these tests are exploratory and uncorrected.

#### Reliability

Internal consistency of the two LLM-side item sets (evidence-based, 11 items; passive, 7 items) was quantified with Cronbach α. Correlations in Multimedia Appendix 2 are reported without correction for attenuation. The four general frequency items were combined as a formative index, the sum of the four item scores (range 0-24), rather than as a reflective scale, for which internal consistency is not the appropriate criterion.

#### Examination grades

Grades were standardized within each module (*z* scores, using the population standard deviation) and only modules with at least 10 respondents were retained. Where a participant reported more than one module grade, the two *z* scores were averaged so that each participant contributes one standardized grade; this applied to 32 participants. This yielded 11 modules and 407 standardized grades. Higher *z* scores denote poorer performance. Associations were quantified with Spearman rank correlations with Fisher z-transformed 95% confidence intervals. All grade analyses are secondary and exploratory and *P* values are reported uncorrected.

#### Sensitivity analyses

Sensitivity analyses for the channel comparison and for the belief-behavior analysis are reported in Multimedia Appendices 7 and 8. Because the associated claims are null findings, the uncorrected P values in these tables are the conservative choice.

## Results

### Participant Flow and Characteristics

In total, 813 questionnaires were accessed and 539 were completed and submitted (66.3%). The planned follow-up deployment, which re-surveyed the first-wave cohort after progression to the second semester, comprised 68 submitted questionnaires, of which 65 passed the attention check and entered the comparison (49 LLM users); 33 reported having participated in the first wave, as intended. It was analyzed separately as a cohort-level plausibility check. This left 471 submitted questionnaires for the primary analysis. We further excluded *n*=2 respondents who reported repeat participation and *n*=22 who failed the attention check, leaving an analytic sample of *n*=447 (Figure 1). Sample characteristics are shown in Table 1.

**Figure 1.**
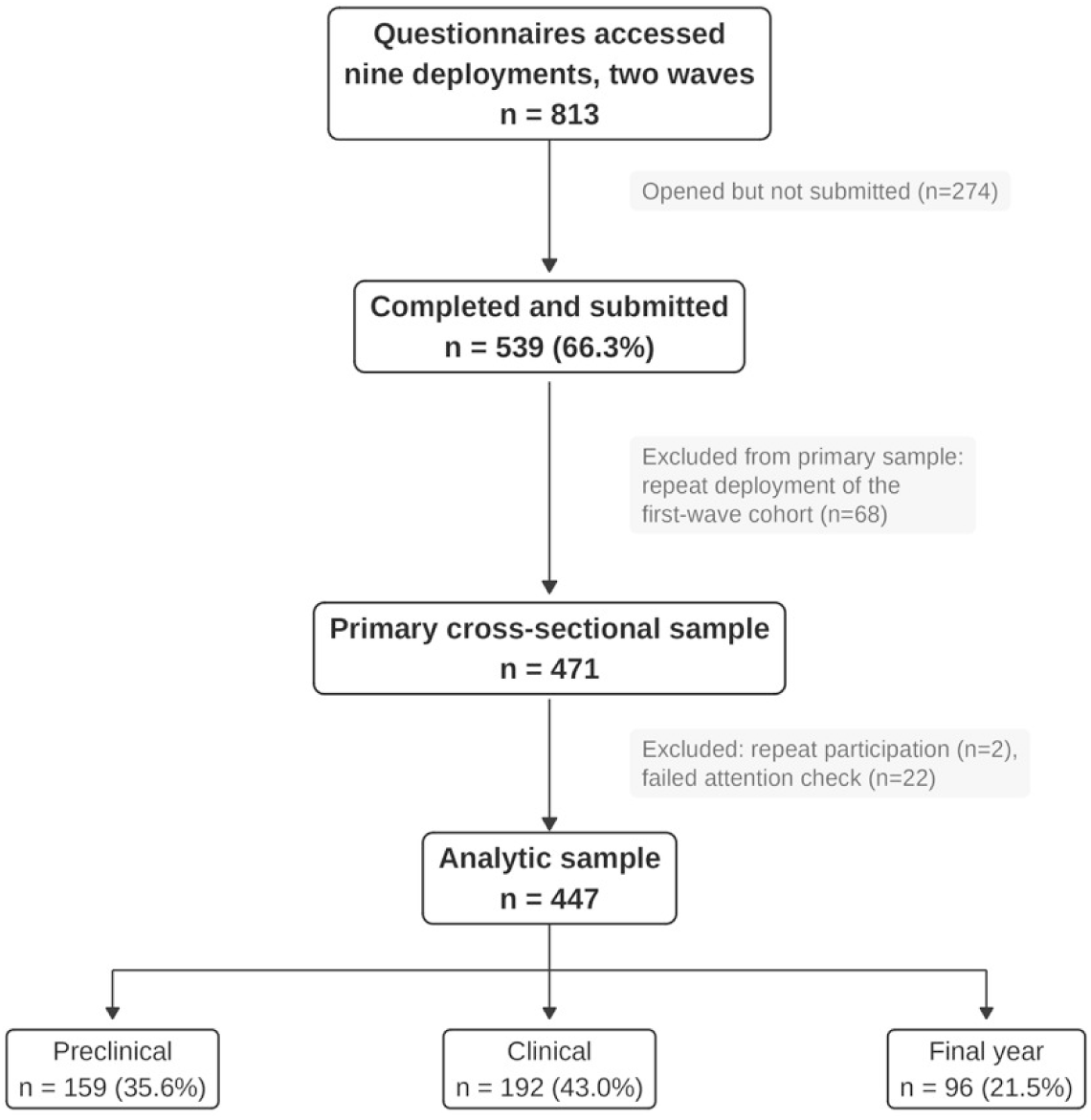
Participant flow. Questionnaires were counted as accessed once a respondent opened the first page. The attention check was an instructed-response item embedded in the battery of LLM strategy items; because that battery was shown only to students reporting LLM use, non-users could not fail it and were retained. Curricular stages: preclinical, first semester; clinical years, fourth to tenth semester; final year, eleventh and twelfth semester.

**Table 1.** Characteristics of the analytic sample (*N*=447)

| Characteristic | Total (*N*=447) | Preclinical<br>(S1)<br>(*n*=159) | Clinical years<br>(S4, S6–10)<br>(*n*=192) | Final year<br>(S11–12)<br>(*n*=96) |
|---|---|---|---|---|
| Age, years |  |  |  |  |
| ≤18 | 12 (2.7) | 12 (7.5) | 0 (0) | 0 (0) |
| 19-21 | 156 (34.9) | 113 (71.1) | 43 (22.4) | 0 (0) |
| 22-24 | 144 (32.2) | 24 (15.1) | 108 (56.2) | 12 (12.5) |
| 25-28 | 95 (21.3) | 7 (4.4) | 31 (16.1) | 57 (59.4) |
| ≥29 | 40 (8.9) | 3 (1.9) | 10 (5.2) | 27 (28.1) |
| Gender |  |  |  |  |
| Female | 321 (71.8) | 119 (74.8) | 133 (69.3) | 69 (71.9) |
| Male | 121 (27.1) | 39 (24.5) | 56 (29.2) | 26 (27.1) |
| Not stated | 5 (1.1) | 1 (0.6) | 3 (1.6) | 1 (1.0) |
| Time of data collection |  |  |  |  |
| Wave 1 (January 2026) | 160 (35.8) | 159 (100) | 1 (0.5) | 0 (0) |
| Wave 2 (June-July 2026) | 287 (64.2) | 0 (0) | 191 (99.5) | 96 (100) |
| LLM use for studying |  |  |  |  |
| Any use | 338 (75.6) | 105 (66.0) | 169 (88.0) | 64 (66.7) |
| At least weekly<sup>a</sup> | 235 (52.6) | 73 (45.9) | 135 (70.3) | 27 (28.1) |
| Daily or more often<sup>a</sup> | 108 (24.2) | 31 (19.5) | 73 (38.0) | 4 (4.2) |
| Share of self-study time with LLMs, % (median, IQR)<sup>b c</sup> | 20 (10-40) | 15 (7-30) | 30 (10-45) | 12.5 (5-20) |
| At least 5 hours per week with LLMs<sup>b</sup> | 65 (19.2) | 23 (21.9) | 40 (23.7) | 2 (3.1) |

<sup>a</sup> On the 7-point frequency scale (0=never to 6=several times a day): at least weekly, score ≥3; daily or more often, the two highest categories (score ≥5).
<sup>b</sup> Among LLM users only (*n*=338 overall; 105 preclinical (S1), 169 clinical years (S4, S6–10), 64 final year (S11–12)).
<sup>c</sup> Entered as a number between 0 and 100.
Values are n (%) unless stated otherwise. The surveyed cohorts were grouped based on the iMED curriculum as preclinical (S1), clinical (S4, S6–10), and final year (S11–12). The preclinical group (S1) was surveyed entirely in the first wave (January 2026), whereas the clinical (S4, S6–10) and final-year cohorts (S11–12) were surveyed in the second wave (June to July 2026). To assess whether differences between curricular-stage groups might have been influenced by the timing of survey administration, the ninth deployment re-surveyed the first-wave cohort in the second semester and was analyzed separately (reported in Participant Flow and Characteristics).

In the separately analyzed follow-up deployment, 3 of 57 comparisons with the first-semester sample were nominally significant against a chance expectation of 2.85 (binomial *P*=.55) and none survived false discovery rate correction (smallest *q*=.60); none involved the LLM-assisted strategy items or the measures of LLM use (all *P*≥.08). The follow-up sample therefore did not differ detectably from the first-semester sample.

### Extent of LLM Use and Acceptance

Overall, *n=338 of 447 students* (75.6%) reported using LLMs for studying, and *n*=235 (52.6%) reported weekly use. Across the surveyed cohorts, the frequency of LLM use was highest in the clinical cohorts (S4, S6–10), lower in the preclinical cohort (S1), and lowest in the final-year cohorts (S11–12) (all Holm-corrected *P*≤.03; Table 1, Figure 2). The share of self-study time spent with LLMs showed a similar pattern: it was highest in the clinical cohorts (S4, S6–10), with no difference between the preclinical cohort (S1) and the final-year cohorts (S11–12). Weekly time spent studying with LLMs showed a different pattern: the preclinical cohort (S1) and clinical cohorts (S4, S6–10) were comparable, whereas the final-year cohorts (S11–12) spent less time studying with LLMs.

**Figure 2.**
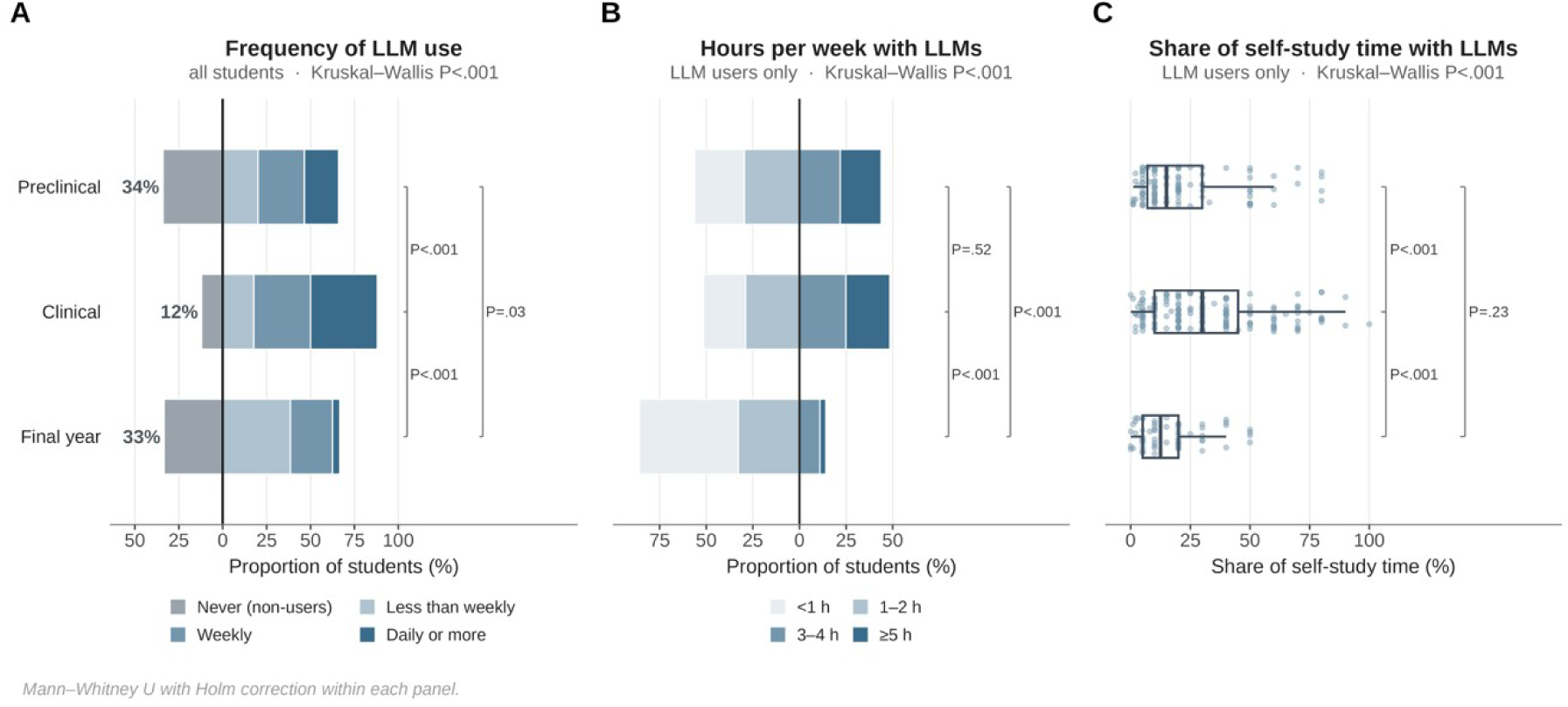
Amount of LLM use across the preclinical (S1), clinical (S4, S6–10), and final-year (S11–12) cohorts. (A) Frequency of LLM use among all students (*N*=447) and (B) hours per week among users (*n*=338), both asked on 7-point scales and collapsed into four categories for display. (C) Share of self-study time spent with LLMs among users; each point is one student, with boxes showing the median and interquartile range. Overall comparisons are Kruskal-Wallis tests (*df*=2, all *P*<.001); brackets give pairwise Mann-Whitney U tests with Holm correction within each panel.

Acceptance of LLMs was high and followed the same curve as the amount of use. Among users, 82.8% agreed that LLMs increase their learning efficiency, 83.4% found them straightforward to use and 79.9% intended to keep using them. For all three items, agreement was highest in the clinical cohorts (S4, S6–10) and lower in the preclinical cohort (S1) and final-year cohorts (S11–12), most clearly for the intention to continue (88.2% vs 68.6% and 76.6%, respectively; all three items Kruskal-Wallis *P*≤.002).

Students also perceived LLMs as time-saving: 54.1% reported shorter weekly study time. Perceived savings were greatest in the clinical cohorts (S4, S6–10; 62.7%) and smallest in the final-year cohorts (S11–12; 37.5%; Multimedia Appendix 1).

### Learning Strategies Used With LLMs

Students reported using a wide range of LLM-assisted learning strategies. The median user reported at least occasional use of 10 of the 18 strategies (IQR 7-15) and weekly use of 3 (IQR 1-6). Almost all users reported at least occasional use of evidence-based (95%) and passive strategies (96.7%), while 66.6% and 72.2%, respectively, reported using them at least weekly. Internal consistency of the two item sets was acceptable (evidence-based, 11 items, Cronbach α=.86; passive, 7 items, α=.75).

At the item level, restudy and rereading strategies were among the most frequently reported, led by generating and rereading bullet points (mean score [M] 2.21) and requesting explanations without subsequent self-testing (*M*=2.11). Within retrieval practice, requesting an explanation followed by self-testing was most frequent (*M*=2.11). Spacing strategies were less frequent overall, while interleaving (*M*=0.74) and generation before study (*M*=0.70) were among the least frequently reported strategies. All seven passive strategies were reported more often than interleaving or generation before study (Figure 3).

**Figure 3.**
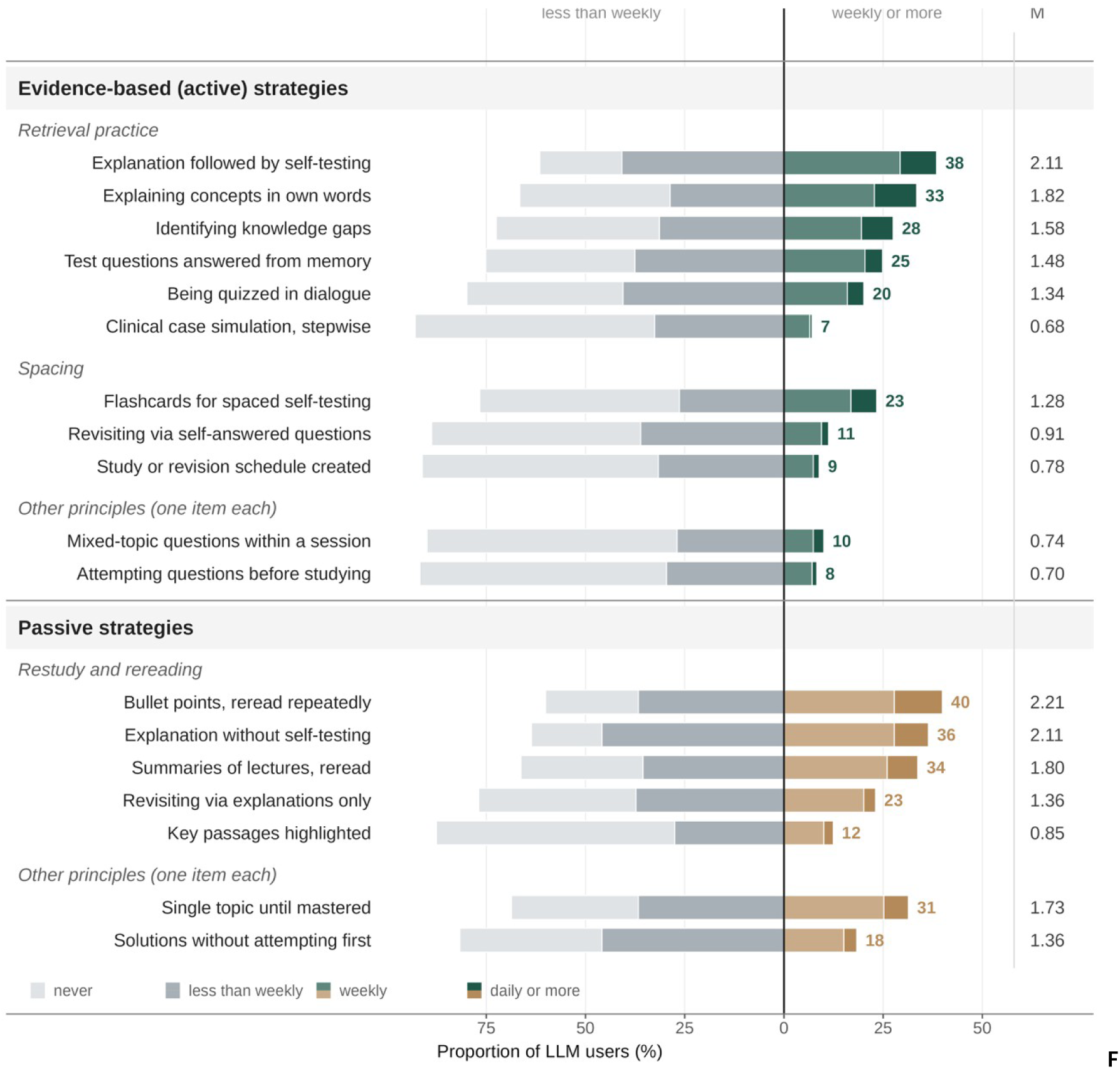
Prevalence of 18 LLM-assisted learning strategies. LLM users only (*n*=338). Each strategy was rated on a 7-point frequency scale from 0 (never) to 6 (several times a day), collapsed into four categories for display. Strategies are grouped by learning principle. Within the evidence-based block, retrieval practice and spacing are shown as separate categories and the single-item principles (generation before study, interleaving) are combined under "other principles"; the passive block is structured in the same way, with restudy and rereading shown separately and the single-item principles (blocked practice, solution seeking) combined. Bar color families indicate strategy type. M: mean score on the full 0-6 scale. Item labels are abbreviated; full item wording is provided in Multimedia Appendix 4.

### Passive Use Dominates Only in the LLM Channel

When asked to choose between opposing approaches in their general studying, students preferred the evidence-based option in both contrasts (Figure 4A): free recall over rereading (54% vs 18%) and mixing topics over completing one first (57% vs 43%); both Holm-adjusted *P*≤.008.

**Figure 4.**
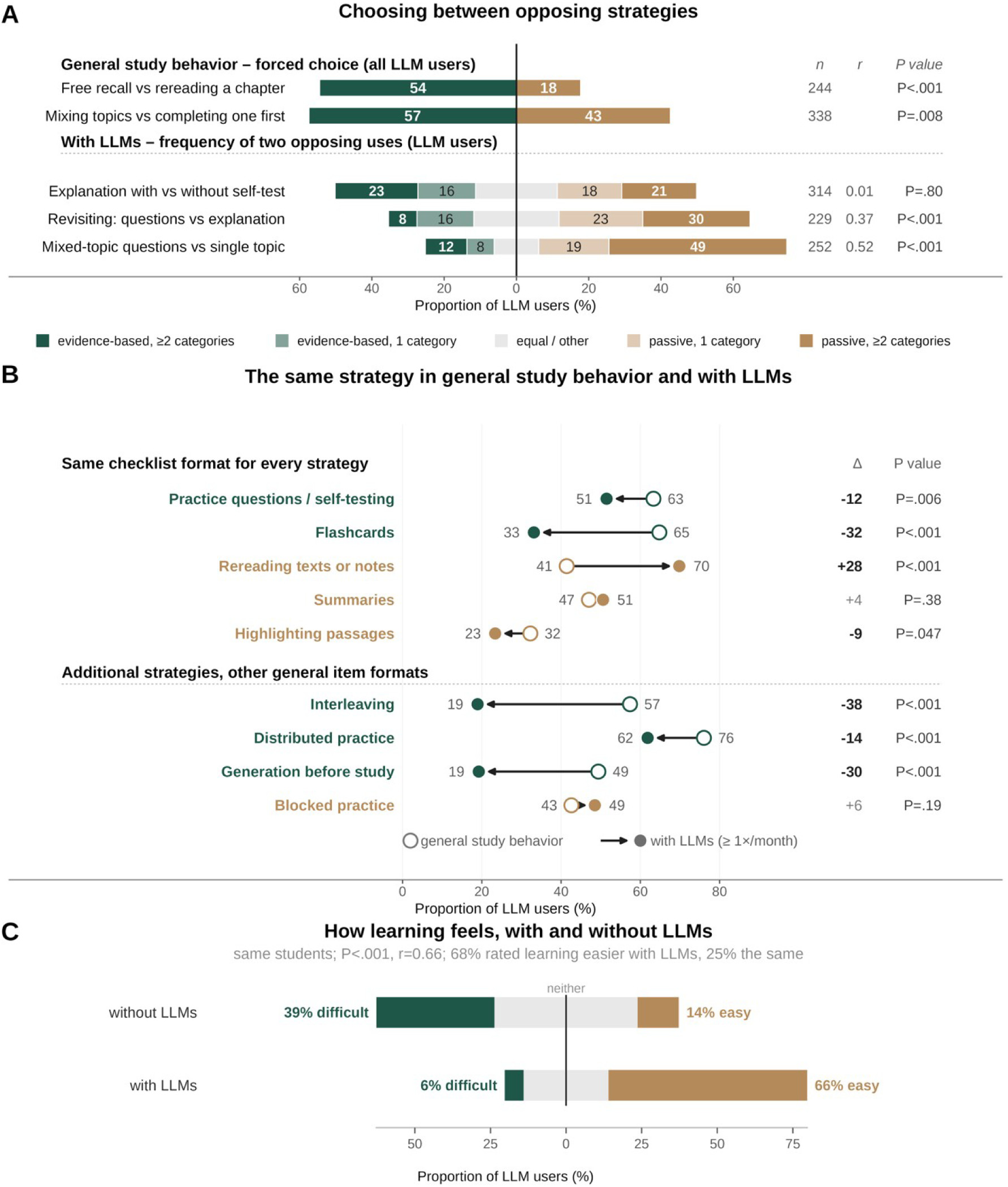
Study-strategy preferences and perceived ease with and without LLMs. LLM users only (*n*=338). (A) General-study forced choices (top) and paired contrasts between opposing LLM-assisted strategies (bottom); n is the number of respondents entering each test, whereas percentages refer to all 338 LLM users; 28% selected “another technique” for the free-recall item. (B) Paired prevalence of matched strategies in general study (open circles) and LLM-assisted study (filled circles; ≥monthly use); Δ denotes the percentage-point difference. (C) Perceived ease of studying with versus without LLMs. General-study forced choices were analyzed using binomial tests, paired LLM contrasts and perceived ease using Wilcoxon signed-rank tests, and paired prevalences using McNemar tests; *P* values were Holm-adjusted within panels. Green indicates evidence-based and ochre passive strategies. Detailed sensitivity analyses are provided in Multimedia Appendix 7.

Within LLM use, the preference for the evidence-based option reversed in two of the three contrasts and disappeared in the third (*P* values Holm-adjusted across the three). When revisiting old topics, students relied more often on ready-made explanations than on self-answered questions (53% vs 24%; *r*=0.37) and single-topic sessions were reported more often than mixed-topic questioning (69% vs 19%; *r*=0.52; both *P*<.001), whereas the reports of explanations with and without subsequent self-testing were balanced (39% each, *P*=.80).

When the matched strategy indicators were compared across both contexts (Figure 4B; *P* values Holm-adjusted across the nine contrasts), all five evidence-based strategies were reported less often with LLMs, from −12 percentage points for practice questions (95% CI −19 to −5; *P*=.006) to −38 for interleaving (95% CI −44 to −32; all others *P*<.001). Results were mixed for passive strategies: rereading was reported far more often with LLMs (Δ=+28, 95% CI +21 to +36; *P*<.001) and highlighting less often (Δ=−9, 95% CI −16 to −2; *P*=.047), while summaries and blocked practice did not differ. Across all wording-coherent combinations examined (alternative general-side anchors, alternative compositions of the LLM-side score and three frequency thresholds) the relative shift toward LLM-assisted study was consistently greater for passive than for evidence-based strategies at every threshold and under every anchor, with the exception of highlighting (Multimedia Appendix 7).

Studying was perceived as easier with LLMs (Figure 4C): 66% rated LLM-assisted study as easy compared with 14% without LLMs. At the individual level, 68% rated studying with LLMs as easier (*P*<.001; *r*=0.66).

### Heavy LLM Use Does Not Displace Evidence-Based Study

Higher-intensity LLM use was not associated with less evidence-based strategy use in general study (Multimedia Appendix 3). Among users, the share of self-study time spent with LLMs was unrelated to the formative index of general strategy use (ρ=−0.01; 95% CI −0.11 to 0.10; *P*=.90; *n*=338), and none of the group comparisons remained significant after false discovery rate correction. Results were unchanged after adjustment for curricular-stage group and were similar across the preclinical (S1), clinical (S4, S6–10), and final-year (S11–12) cohorts.

### Metacognitive Beliefs Align With General, Not LLM-Assisted, Study

Stated beliefs about learning were associated with general study behavior but not with LLM-assisted strategy use (Figure 5). Students who preferred free recall over rereading a chapter more often practiced weekly retrieval in their general studying (77% vs 64%, *P*=.01) and used practice questions more often (70% vs 56%, *P*=.01), with no corresponding differences in LLM-assisted study (both *P*≥.72). Endorsing self-testing because it yields more learning than rereading was associated most strongly with general flashcard use (77% vs 50%, Δ=+27, *P*<.001) and weekly retrieval (Δ=+13, P=.010) and nominally with less rereading (Δ=−14, *P*=.02) and highlighting (Δ=−12, *P*=.03). With LLMs, none of the five matched LLM-side strategy scores differed between belief groups (all |Δ| ≤3 percentage points, all *P*≥.63). This pattern was robust across sensitivity analyses (Table S2 in Multimedia Appendix 8). Formal belief-by-context interaction tests supported this dissociation. Across the seven matched contrasts available for the two beliefs (two for the free-recall belief, five for the self-testing belief), belief-related differences were at most 3.0 percentage points in LLM-assisted study compared with up to 27.5 points in general study. Interactions were nominally significant for both free-recall contrasts (pooled OR 0.50, 95% CI 0.29-0.85; *P*=.01; difference-in-differences +15.2 percentage points, 95% CI +3.5 to +26.5) and for flashcard use under the self-testing belief (OR 0.32, 95% CI 0.17-0.60; *P*<.001). The remaining contrasts were nonsignificant (*P*=.06-.74), although all except practice questions pointed in the same direction.

**Figure 5.**
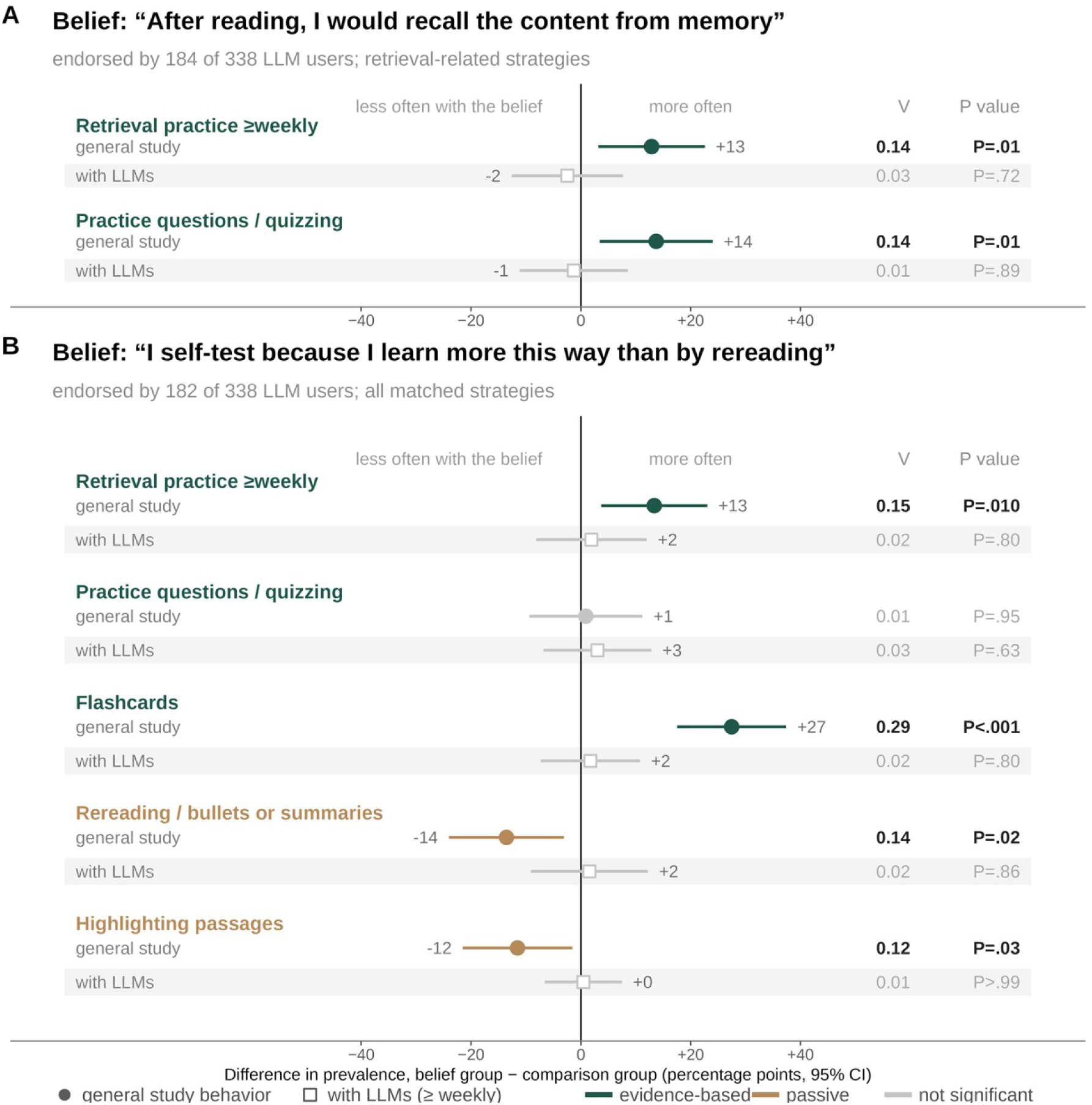
Metacognitive beliefs about learning and study behavior in both channels. LLM users only (*n*=338). Each row shows the difference in prevalence between students who endorsed and students who did not endorse the belief (percentage points with 95% CI); filled circles denote general study behavior and open squares LLM-assisted study (≥weekly use). Gray denotes P≥.05. (A) Preference for free recall over rereading (184/338). (B) Belief that self-testing yields more learning than rereading (182/338). LLM-assisted strategy use was dichotomized at weekly use; retrieval practice used the same weekly threshold in both contexts. Δ denotes the percentage-point difference with 95% CI. *V denotes Cramér V, and P values are from χ² tests with continuity correction. Green indicates evidence-based and ochre passive strategies. LLM: large language model; CI: confidence interval. Sensitivity analyses are reported in Multimedia Appendix 8*.

Perceptions of LLMs were associated with the amount, but not differentially with the composition, of LLM use (Multimedia Appendix 2): All three amount measures correlated with all four perceptions (perceived efficiency gains, ease of use, ease of learning with LLMs and intention of future use; ρ=0.24 to 0.56, all *q*<.001); evidence-based and passive strategy scores showed similar correlations (ρ=0.28 to 0.51, all q<.001; all P≥.40). Neither the four perceptions nor the perceived change in weekly study time was associated with the standardized grade among users with a grade (all |ρ|≤0.03, all *P*≥.56; *n*=309). Perceived difficulty of studying without LLMs was the exception. Students who found studying without LLMs harder had poorer grades (ρ=−0.20; 95% CI −0.30 to −0.09; *P*<.001; *n*=309), an association that persisted after adjustment (ρ_adj_=−0.16; *P*=.004). They also spent a larger share of their study time with LLMs (ρ=−0.33; *P*<.001).

### Association With Examination Grades

In exploratory analyses of self-reported module grades (*n*=407), seven evidence-based general-study behaviors were associated with better grades (ρ=−0.21 to −0.10; all *P*≤.048), with the strongest associations for distributed study, retrieval practice, and spaced repetition; cramming was associated with worse grades (ρ=+0.13; *P*=.01) (Figure 6A).

**Figure 6.**
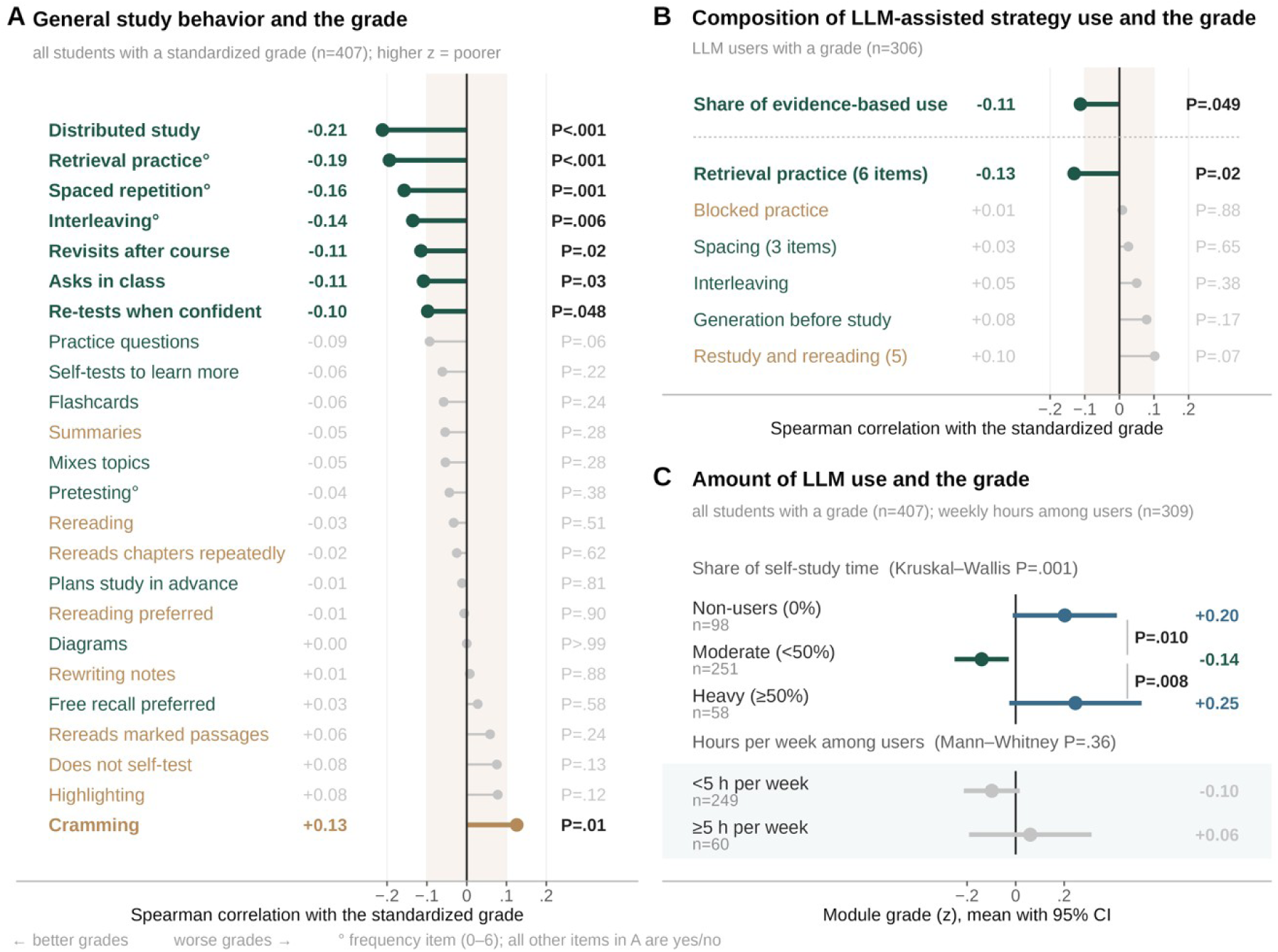
Study behavior, composition and amount of LLM use versus the module grade. Positive *z* scores indicate poorer grades. Green indicates evidence-based and ochre passive strategies; gray indicates *P*≥.05, and the shaded band denotes |ρ|<0.10. (A) Spearman correlations between general study strategies and standardized grades among participants with grade data (*n*=407); ° denotes frequency items. (B) Associations between the composition of LLM-assisted strategy use and grades among LLM users (*n*=306). (C) Standardized grades by relative and absolute LLM use; points show group means with 95% CIs. Group comparisons used Kruskal-Wallis and Mann-Whitney tests with Holm correction for pairwise comparisons. All other grade analyses were exploratory and uncorrected.

Among LLM users with calculable strategy shares (*n*=306), a higher share of evidence-based strategies was associated with better grades (ρ=−0.11; *P*=.049). Retrieval practice was likewise associated with better grades (ρ=−0.13; P=.02) (Figure 6B). Grades also differed by the share of self-study time spent with LLMs: moderate users had better grades than non-users and heavy users (Kruskal-Wallis P=.001; Holm-adjusted P=.010 and P=.008; ε²=0.03), whereas weekly hours were unrelated to grades (*P*=.36) (Figure 6C).

## Discussion

### Principal Findings

Compared with general study, matched evidence-based strategies were reported less often with LLMs; passive strategies were maintained or more frequent, except for highlighting. We describe this pattern as an LLM-associated passive strategy shift. Metacognitive beliefs were associated with strategy use in general study but not with LLM-assisted strategy use, suggesting a potential LLM-specific metacognitive transfer gap. LLMs were widely used, positively perceived and accounted for a median of 20% of users’ self-study time.

### Comparison With Prior Work

Our strategy-level assessment extends surveys organized by purpose of use [24] or by curricular phase [23], chat-log analyses in undergraduate computer science [27], and measures of regulation phases [26]. A systematic review of 72 empirical studies identified students’ study habits and self-regulation as relatively unexplored [39]. In our study students used a broad repertoire of familiar strategies through distinct LLM interactions. To our knowledge, this is the first published survey to characterize this repertoire and compare the same learners’ strategy use across these contexts; previous studies assessed performance or learner agency rather than strategy use [17, 40].

General study and LLM-assisted study overlap, with LLM-assisted study representing the smaller share. Therefore, lower absolute frequencies of LLM-assisted strategies do not demonstrate failed transfer. Our key observation is the nonuniform pattern across strategies, considered alongside the within LLM contrasts. LLMs’ low-friction explanations, summaries and solutions may facilitate bypassing desirable difficulties [4, 41], consistent with the greater perceived ease, resulting in an LLM-associated passive strategy shift. Experimental reductions in germane cognitive load and justification quality relative to search-based inquiry provide a parallel [16]. However, this interpretation remains tentative: perceived ease was not clearly associated with the relative use of evidence-based or passive strategies within LLM-assisted study, possibly reflecting interindividual differences in experienced difficulty.

Perceived efficiency and intention to continue using LLMs were associated with engagement, but not with effective strategy composition or examination performance. These perceptions therefore appear to offer limited information about how effectively LLMs are used for learning, consistent with the distinction between perceived fluency and durable learning [29]. Our findings extend acceptance research linking perceived usefulness to intended use without assessing learning outcomes [42].

Foundational surveys used the self-testing item adopted here to examine students’ metacognitive beliefs about testing as a means of assessing knowledge versus enhancing learning [28, 30, 31]. Building on this approach, our findings suggest a gap between endorsing the learning benefits of self-testing and applying retrieval-based strategies with LLMs. This raises the broader hypothesis of an LLM-specific metacognitive transfer gap: established beliefs about effective learning may not consistently guide strategy use in LLM-assisted study. This hypothesis aligns with theoretical work proposing metacognitive monitoring as a cross-cutting mechanism that moderates the effects of generative AI across levels of cognitive processing [43]. This gap is consistent with documented discrepancies between knowledge and self-regulated study behavior [33], and metacognitive laziness in generative-AI-supported learning [20]. General knowledge of effective learning may therefore need to be complemented by understanding how to apply it with LLMs.

The pattern may partly reflect the medium: perceived media ease has been linked to lower invested mental effort [44], and performance can differ across media within the same learner [45]. Alternatively, students may be transferring existing passive habits into a convenient medium. Our design cannot determine which pattern underlies the observed strategy use. More extensive LLM use was not associated with less evidence-based general studying, arguing against general displacement and suggesting that the pattern is specific to LLM-assisted study.

Exploratory grade analyses showed associations in the expected directions in both general study [28] and LLM-assisted study, supporting the distinction captured by the strategy measures and the potential relevance of strategy composition. These associations require caution because grades were self-reported and the analyses were exploratory with multiple comparisons.

### Implications for Medical Education

Medical education should provide LLM-specific metacognitive training that translates established learning principles into AI-assisted studying and helps students recognize whether interactions preserve or bypass desirable difficulties. As almost all users reported at least occasional use of evidence-based LLM-assisted strategies, such training could build on students’ existing experience and help consolidate these practices into more consistent study routines. Examples include generating answers before requesting solutions [3], retrieval practice with feedback and repeated review through active recall [2]. Supporting evidence includes experimentally tested safeguards that largely avoided the poorer unaided performance seen with unguarded LLM access versus no access in secondary-school students [17], and, in a non-randomized delayed-intervention study without a never-treated control group, supervised ChatGPT-assisted retrieval tutorials with knowledge gains sustained at one and three months in medical students [46].

Evidence on metacognitive scaffolds in AI-supported learning is still thin and inconsistent: reported effects range from none on achievement to large on self-report measures of metacognition [47, 48], while few studies use designs capable of identifying sustained effects [49]. One school-based randomized trial found no advantage of a cognitive-strategy scaffold over a standard chatbot that withheld pedagogical prompting [50]. None has targeted the LLM-specific metacognitive transfer gap proposed here. Developing and evaluating targeted training, alongside mapping students’ use of evidence-based strategies, should therefore be a priority for medical education.

### Strengths and Limitations

Key strengths include the broad, behaviorally specific strategy inventory, the within-student comparison of general and LLM-assisted study, cognitive pretesting of the questionnaire, and systematic examination of alternative operationalizations. Limitations include the cross-sectional, self-reported design. The study cannot establish causal effects of LLM use on strategy change, retention, or clinical reasoning. Recall, fixed item order, and socially desirable reporting may have influenced responses.

The general and LLM-assisted measures captured corresponding strategies but were not identical in wording and, for some comparisons, response format; the sensitivity analyses characterize this dependence but do not establish measurement equivalence. The observed pattern was nevertheless robust across alternative operationalizations, including different anchors, score compositions, and frequency thresholds. The newly developed LLM items were cognitively pretested but have not yet been validated against observed LLM interactions. Belief assessment was based on two established items, and smaller LLM-side associations cannot be excluded. Importantly, direct context-by-belief interaction tests supported context-dependent belief-strategy coupling.

The single-center sample and recruitment during teaching sessions may limit generalizability. Curricular stage was partly confounded with survey wave; the prespecified ninth deployment provided a cohort-level plausibility check but could not fully separate curricular-stage from timing effects. Because the number of students exposed to recruitment was unknown, a population response rate could not be calculated; the 66.3% figure represents submitted questionnaires as a proportion of accessed questionnaires and is a lower bound for the participation and completion rates defined by CHERRIES [34] rather than a response rate. Selection and nonresponse bias therefore cannot be quantified. Because the attention check was embedded in the LLM-strategy module, data-quality screening differed by LLM-user status. Because the two first-semester deployments addressed the same cohort within one week and the prior-participation item was absent there, undetected duplicate responses cannot be ruled out in the preclinical group. Finally, grade analyses were exploratory and based on self-reported results from different examinations that were not necessarily aligned temporally with the reported study practices.

## Conclusions

LLMs are already a substantial part of medical students’ learning. Problematically, students appear less likely to carry evidence-based learning strategies into the LLM context, an LLM-associated passive strategy shift, even when they use these strategies otherwise and endorse their value. These findings motivate investigation of a possible LLM-specific metacognitive transfer gap. The educational challenge is to structure LLM-supported learning so that retrieval, generation, spacing and other productive difficulties remain part of the learning process. Experimental and longitudinal studies should test whether such designs improve retention and transfer.

## Data Availability

All data produced in the present study are available upon reasonable request to the authors.

## Acknowledgments

We thank all students who participated in the survey. The authors used the generative AI models Claude Opus 5 and Claude Fable 5.1 (Anthropic) to draft and debug the R code for the statistical analyses and figures, to verify the reported statistics against the raw data, and to assist with language editing and revision of author-written text, including suggested rewordings that the authors checked against the data and adopted or modified. No results or references were generated by these tools. The authors reviewed and edited all output and take full responsibility for the content of the manuscript.

## Authors’ Contributions

MM conceived the original study idea in discussion with PMK. MM and BJL further developed the concept and designed the study. PMK, BJL and MM led the development of the questionnaire, with contributions from CM, HR, YR, and LR. PMK and BJL jointly led project administration. BJL, MM, CM, SJ, JVP, ODV, and YR carried out participant recruitment and data collection. BJL and MM performed the statistical analyses and prepared the figures and tables, with TR providing support with R programming. BJL and MM drafted the initial manuscript with support of CM. PMK supervised the project and critically revised the manuscript for important intellectual content. All authors read, critically revised and approved the final version of the manuscript and agree to be accountable for all aspects of the work.

## Abbreviations

AI: artificial intelligence
ANOVA: analysis of variance
CHERRIES: Checklist for Reporting Results of Internet E-Surveys
CI: confidence interval
iMED: integrated medical curriculum of the University Medical Center Hamburg-Eppendorf
IQR: interquartile range
LLM: large language model
OR: odds ratio
STROBE: Strengthening the Reporting of Observational Studies in Epidemiology

## Multimedia Appendices

Multimedia Appendix 1. Acceptance of LLMs and perceived change in weekly study time.

Multimedia Appendix 2. Perceptions of LLM use and how LLMs are used.

Multimedia Appendix 3. General study behavior by amount of LLM use.

Multimedia Appendix 4. Full German wording of all questionnaire items and an English translation.

Multimedia Appendix 5. Overview of the survey deployments (Table S3).

Multimedia Appendix 6. Correspondence between the general-behavior and the LLM-assisted items for each learning strategy.

Multimedia Appendix 7. Sensitivity analyses of the general-versus-LLM comparison (Table S1).

Multimedia Appendix 8. Sensitivity analyses of the belief-behavior comparison (Table S2).

Multimedia Appendix 9. CHERRIES checklist.

Multimedia Appendix 10. STROBE checklist for cross-sectional studies.

